# Within-Visit Blood Pressure Change Is Mostly State Variation and Does Not Improve Prediction of Hypertension Beyond Blood Pressure Level: A Prospective Cohort Analysis in UK Biobank

**DOI:** 10.64898/2026.11.28.26369193

**Authors:** Bingcheng Xu, Qiai Li, Taolin Yang, Jin Zheng, Xiaoxin Shen, Qian Jiao, Xuefeng Lai, Jinfeng Yang

## Abstract

**Background:** A UK Biobank study reported that the difference between 2 consecutive clinic systolic blood pressure (BP) readings predicts new-onset hypertension independently of BP level. Whether it is a stable trait, or survives appropriate BP adjustment, is unknown.

**Methods:** In this prospective cohort, following a protocol written before analysis (pre-specified gate; robustness analyses as pre-run amendments; later analyses post hoc), we estimated the intraclass correlation (ICC) across visits of ΔSBP, the systolic change from reading 1 to 2 (gate, ICC ≥0.10), reproduced the published association with incident hypertension, decomposed it by BP adjustment including BP from another visit, and assessed added predictive value.

**Results:** Among 39,699 participants remeasured a median 9.4 years later, the ICC of ΔSBP was 0.054 (95% CI, 0.043–0.064; 0.11 [0.09–0.13] extrapolated to zero interval), versus 0.56–0.68 for mean SBP. Among 409,437 participants (97,447 events), the top-versus-bottom-quartile hazard ratio (HR) for |ΔSBP| was 1.20 (1.18–1.22) without BP (published, 1.19); 1.20 with the original lower-reading adjustment; and 1.02 (1.00–1.04) with mean BP. With BP from a later visit, the pooled HR was 1.00 (0.92–1.09). Adjusting for reading 1 or 2 alone gave 0.87–0.94 and 1.08–1.12, reproduced by a no-effect simulation. A residual association with a later-visit baseline (HR 1.10–1.16) persisted after stricter exclusions. Adding |ΔSBP| changed the C statistic by <0.0001.

**Conclusions:** The 2-reading difference is mostly within-person variation; its association with hypertension is mostly explained by BP level and adds no predictive value. Within this 2-reading paradigm it should not mark reactivity or hypertension risk.

**Clinical Perspective:** *What Is New?:*

- In UK Biobank, the difference between 2 consecutive clinic systolic readings had an intraclass correlation of 0.05 to 0.10 across visits 2 to 11 years apart, so it is mostly within-person state variation.
- Its published association with incident hypertension was close to null after adjustment for mean BP (HR 1.02) or for BP from another visit (1.00; 95% CI, 0.92–1.09), and adjustment for reading 1 or reading 2 alone reversed its direction, a signature of mathematical coupling.

*What Are the Clinical Implications?:*

- The 2-reading difference should not be used as a marker of reactivity or hypertension risk; the average of repeated readings is the repeatable estimate of usual BP.
- Studies of within-visit BP indices should report repeatability and adjust for BP that is not computed from the same readings.

## Introduction

Measuring blood pressure can raise it. In intra-arterial recordings, BP and heart rate rose within minutes of a physician’s arrival and declined over the following minutes, an “alerting reaction” distinct from sustained hypertension [1]. Guidelines therefore recommend several office readings and discourage reliance on the first [2,3]. In UK Biobank, Jin et al. reported that the absolute difference between 2 consecutive automated systolic readings predicted incident hypertension, mortality, and cardiovascular events among 416,922 adults without hypertension; the fully adjusted HR for new hypertension, top versus bottom quartile, was 1.19 (95% CI, 1.17–1.21) [4].

A 2-reading difference combines device and observer error, beat-to-beat variability, and any genuine alerting response. Only an alerting response would be expected to persist within a person over years and, because it is sympathetically mediated, to move with heart rate. Jin et al. used a single visit and the absolute difference and did not examine pulse rate, so their design could not separate trait from noise. Measurement error alone could be substantial: a device-versus-observer SD of about 4.5 mmHg for the Omron 705IT implies an SD of up to about 6.4 mmHg in a 2-reading difference [5].

Earlier studies mostly measured within-visit variability as the SD of 3 readings. In NHANES III, this SD was not associated with all-cause or cardiovascular mortality after adjustment for mean SBP, and it correlated weakly between the home interview and the examination visit (Spearman r=0.09) [6]. In a later NHANES analysis, diastolic within-visit variability was associated with mortality and improved reclassification [7]. In older Chinese adults, diastolic within-visit indices were associated with cardiovascular events (HR 1.03–1.09 per SD) [8], and in a Thai community cohort the maximum difference between 3 readings was associated with mortality only before adjustment for mean BP and other covariates [9]. None of these studies estimated repeatability against a positive control over several intervals, examined how the choice of BP variable interacts with an index computed from the same readings, or tested whether the index improves discrimination or net benefit.

If measurement reactivity is a trait, nocturnal arousal is a plausible correlate. Disturbed sleep is linked to sympathetic activation and higher BP [10], and the cuff itself can disturb sleep during ambulatory monitoring [11,12]. People whose sleep fragments easily may also respond more strongly to being measured while awake. In UK Biobank, poorer sleep predicts incident hypertension [13,14], and accelerometer-derived sleep measures are moderately reproducible over 3 to 4 years [15], but sleep has not been related to how BP behaves during measurement.

Following a protocol written before the data were analyzed, we asked 2 questions. First, is within-visit reactivity, defined as the signed change in SBP and pulse rate from reading 1 to reading 2, repeatable within individuals across visits years apart? Second, does the published association of the 2-reading difference with incident hypertension hold once BP level is accounted for? The first question was a gate: analyses of nocturnal arousal and of reactivity as an exposure were to proceed only if it was met. It was not met, so we report repeatability as the primary result and the pre-specified replication and decomposition of Jin et al. as the calibration analysis, followed by 4 robustness analyses chosen so that they could overturn that conclusion.

## Methods

### Data Availability

UK Biobank data are available to approved researchers. The analysis code, synthetic-data generator and tests are in ukb_reactivity/ and are archived with the protocol on OSF (https://doi.org/10.17605/OSF.IO/DCGFK), together with SHA-256 checksums and run logs.

### Study population

UK Biobank recruited about 500,000 adults aged 40 to 69 years at 22 centers in 2006 to 2010 (instance 0, I0). Subsets returned for a repeat assessment (I1), for the imaging visit from 2014 (I2), and for a repeat imaging visit (I3). We used a local release with 502,401 participants. The analysis protocol, including the decision gate, and the full analysis code were written and tested on synthetic data before the real data were analyzed. They were archived on OSF with both protocol amendments after the analyses had been run (https://doi.org/10.17605/OSF.IO/DCGFK), and the archive states this order. Supplementary Table S1 lists deviations from the protocol. The study was approved by the North West Multi-centre Research Ethics Committee, all participants gave written informed consent, and the report follows STROBE and RECORD.

### Blood pressure measurement

Trained nurses measured BP on the left upper arm with an Omron 705 IT monitor, with a cuff chosen by mid-arm circumference and the participant seated; staff were instructed not to converse. Between reading 1 and reading 2, staff completed Interview Part 2 and the finger pulse-wave measurement, and a software timer enforced at least 1 minute between readings. Pulse rate was recorded with each automated reading (field 102). A visit was used only if both automated SBP readings (field 4080) and both pulse rates were present and no manual reading (field 93) was recorded.

### Exposures

At each visit we computed the signed change ΔSBP = SBP2 − SBP1, and likewise ΔDBP and ΔPR; negative values indicate a fall from reading 1 to reading 2. The pre-specified composite reactivity score was the mean of z(−ΔSBP) and z(−ΔPR). To replicate Jin et al., we grouped |ΔSBP| at I0 as in the original paper: ≤3, 4 to 6, 7 to 11, and ≥12 mmHg.

### Outcomes

This release lacks the first-occurrence fields and primary-care records, so we used 2 hypertension definitions.

- **Jin definition (replication):** ICD-10 I10–I13 or I15 in hospital inpatient records (fields 41270/41280) or as a cause of death (fields 40001/40002), dated by the earliest record.
- **Strict definition (this study):** the earliest of the Jin definition (with I14 added), self-reported hypertension (field 20002 codes 1065/1072, dated by field 20008 or the visit date), doctor-diagnosed high BP (field 6150 = 4, dated by the age in field 2966), or BP-lowering medication reported at any visit (fields 6153/6177 = 2, dated by the visit).

Follow-up ran from I0 to the first hypertension record, death, or 30 September 2021, the latest hospital diagnosis date in the release.

### Covariates

Covariates followed Jin Model 3: age, sex, ethnicity (White vs other), education (college degree), Townsend index, smoking, BMI, physical activity (IPAQ group), total cholesterol, self-reported diabetes, and hospital-recorded coronary artery disease, atrial fibrillation, and peripheral artery disease before I0, plus baseline SBP and DBP (mean of the 2 readings). As in the original paper, missing values of categorical covariates formed a separate category. The only covariates with missing values were total cholesterol (6.0%), body-mass index (0.4%), and Townsend index (0.1%), which accounted for the 26,335 participants (6.4%) without complete Model 3 data.

### Statistical analysis

#### Pipeline validation

Before the real data were analyzed, the full code was run on synthetic data shaped like UK Biobank with planted effects. Automated tests confirmed that the code recovered the planted ICC, slopes, and HRs and that the gate failed on pure noise.

### Primary analysis: repeatability (gate)

In participants with valid readings at I0 and I2, the ICC was the between-person variance divided by the total variance in a one-way random-effects model with visit means removed. This equals the restricted maximum likelihood estimate from a linear mixed model with a random intercept per participant and visit as a fixed effect, which we computed as a check. 95% CIs came from 1,000 bootstrap replicates resampling participants. We also estimated the Pearson correlation of ΔSBP with ΔPR at I0 and compared the observed SD of ΔSBP with the SD expected from device error alone (√2 × 4.5 = 6.4 mmHg) [5]. Nocturnal arousal and reactivity were to be tested as exposures only if the ICC was ≥0.10 and the lower confidence limit of the correlation was above 0. Sensitivity analyses estimated the ICC after residualizing each visit’s ΔSBP on age and that visit’s mean SBP; the ICCs of ΔDBP, ΔPR, the composite score, and |ΔSBP|; and the ICC restricted to device IDs with at least 500 readings at each visit.

### Calibration and decomposition

Cox models estimated HRs for incident hypertension in the top versus bottom |ΔSBP| quartile. We first applied the Jin definitions (exclusion of hospital-coded hypertension and of myocardial infarction, stroke, or heart failure before I0; Jin outcome) with their Model 1 (unadjusted), Model 2 (age, sex, ethnicity), and Model 3 (fully adjusted). Replication was pre-defined as overlap of our 95% CI with the published one. To isolate the contribution of BP level, we refitted Model 3 without baseline SBP and DBP and Model 2 with baseline SBP and DBP only. Finally, we refitted Model 3 under the strict definition, excluding anyone with hypertension from any source, or taking BP-lowering drugs, at I0.

### Robustness analyses (protocol amendment 2)

After the calibration result was known, we wrote 4 further analyses and their decision rules into a protocol amendment before running them. The amendment was archived on OSF only after the run (2026-11-10, with the post hoc analyses listed separately) and states this order, so it is a written plan made before analysis, not a time-stamped preregistration. (R1) Because |ΔSBP| and mean BP are computed from the same 2 readings, adjusting one for the other is mathematically coupled. We therefore adjusted for BP measured at a different visit: |ΔSBP| at I0 with BP, covariates, and follow-up from I1 or I2 (R1a, R1b), and |ΔSBP| at I2 with BP from I0 (R1c). In the full Jin cohort, we also corrected the I0 BP adjustment for measurement error by regression calibration, with the calibration model estimated in the repeat-visit sample (R1d). The rule required the upper 95% limit of the R1a HR to be below 1.10. (R2) We estimated ICCs for every pair of visits I0 to I3 with at least 1,000 participants, with mean SBP and mean pulse rate as positive controls, a null distribution from permuted visit pairings, and a random-intercept model over all visits. The rule required a ΔSBP ICC below 0.10 at the shortest interval. (R3) In the Jin Model 3 cohort, we compared models with and without |ΔSBP| quartile by Harrell’s C, the 10-year inverse-probability-of-censoring-weighted AUC and Brier score, the continuous net reclassification index (NRI), and net benefit across threshold probabilities. Harrell’s C was computed in the full cohort and the other measures in a random subsample of 100,000, with 95% CIs from 200 bootstrap replicates. Performance was apparent, without internal validation, because the 2 nested models differed by one 3-df term and were fitted with more than 90,000 events, so optimism is negligible. The rule required both the gain in C and the largest gain in net benefit to be below 0.005. (R4) A multiverse of 60 specifications crossed exclusion criteria, BP adjustment (none, mean, spline, reading 1 only, reading 2 only), and outcome definition; the rule required a median HR below 1.05 across BP-adjusted specifications. Predictive metrics were implemented in base R and the survival package.

### Coupling simulation and causal diagram (added after the robustness analyses)

To show how BP adjustment can create or reverse an association when |ΔSBP| has no effect, we drew a causal diagram and simulated 200,000 people. Usual SBP was normally distributed (mean 135, SD 15 mmHg). Each reading was usual SBP plus independent error (SD 6 mmHg), rounded to whole mmHg, and reading 1 carried an alerting offset of 4 mmHg, close to the observed mean fall of 3.9 mmHg. Incident hypertension depended only on usual SBP (HR 1.57 per 10 mmHg; 12 years of follow-up). Three scenarios varied the error model: (A) equal error at all BP levels; (B) error SD rising by 0.06 mmHg per mmHg of usual SBP, mimicking the observed rise of |ΔSBP| with BP; and (C) as A, without the alerting offset. In each scenario we estimated the top-versus-bottom quartile HR with no adjustment and with adjustment for reading 1, reading 2, their mean, or true usual SBP. After the original authors’ reply, we added adjustment for the lower or higher of the 2 readings and for the lower reading or the mean in 3 categories (<120, 120–139, ≥140 mmHg), with the same seed and data generation.

### Exploratory analyses (not specified in advance)

Five analyses added after the robustness analyses are reported as exploratory. (N1) We compared the prognostic information in reading 1 and reading 2 in a Cox model containing both (with mean DBP and Model 3 covariates) and by the C statistics of models containing either reading alone. (N2) We repeated the decomposition with I1 and I2 as baselines. (N3) We examined the residual association at the imaging visit in the same participants and follow-up with |ΔSBP| from I0 or from I2, in I0 analyses with follow-up truncated to the length available from I2, and in I0 analyses restricted to people who later attended imaging. (N4) We tested an age explanation for that residual with the I0 mean-BP-adjusted HR by baseline age (<50, 50–59, ≥60 years) and a likelihood-ratio test of the quartile-by-age interaction; the paired change in Harrell’s C from adding |ΔSBP| quartile to Model 3 plus mean SBP and DBP, with I0, I1, or I2 as baseline; and an I0 analysis restricted to participants aged ≥60 years with follow-up truncated at 3.3 years, which mimics the age and follow-up of the imaging visit. (N5) After the authors of the original study told us how they adjusted for BP, we refitted Model 3 with their definition (lower of the 2 readings, SBP and DBP each in 3 categories) and compared it with the lower reading as a continuous variable, the mean in 3 categories, and the higher reading.

### Additional post hoc analyses (added after internal review)

Ten analyses were added before submission to address questions raised in internal review; all are post hoc, and their code is archived with the other scripts. (A1) We tested whether the top-versus-bottom quartile HR was equivalent to 1 with 2 one-sided tests (90% CI within the margins). The margins were symmetric on the log scale, 1/1.05 to 1.05 (primary) and 1/1.10 to 1.10 (secondary), and were chosen after the primary estimates were known but fixed before the tests were run; an HR of 1.05 is about the HR for 2.5 mmHg higher mean SBP (HR 1.21 per 10 mmHg for the 2 readings combined). (A2) We pooled R1a and R1b by stacking the 2 cohorts, with baseline hazards stratified by cohort and a robust variance clustered on participant because 5,353 people were in both; a second estimate counted each person once. (A3) Within each visit pair, we estimated the ICC of ΔSBP, and of mean SBP as a control, in tertiles of the individual interval (15 estimates) and modeled it as a linear or exponential function of the interval, weighted by the inverse bootstrap variance, to extrapolate to zero interval. (A4) We extended the coupling simulation with scenario D, in which the alerting offset varied between people (mean 4 mmHg, SD 2.5 or 4 mmHg), recurred at another visit, and itself raised the hazard of hypertension (log HR γ per SD of the offset, 0 to 0.5). Other parameters were those of scenario B. A second visit was simulated with the observed repeatability of mean SBP (ICC 0.67) and, as in R1a, BP from that visit was used for adjustment with follow-up starting there. (A5) We fitted Fine–Gray models with death as a competing event. (A6) We estimated ICCs and HRs separately in women and men and tested the quartile-by-sex interaction by likelihood ratio. (A7) We assessed the 10-year calibration of both R3 models by comparing mean predicted risk with Kaplan–Meier risk in deciles of predicted risk, and by a smoothed calibration curve summarized by the integrated calibration index (ICI), the mean absolute difference between predicted and smoothed observed risk [16]. (A8) For the analyses that start follow-up at a later visit (R1a–R1c and the first-repeat-visit analog), we repeated the models after additionally excluding participants with hypertension from any source before that start—hospital or death record, self-report, or BP-lowering treatment reported at any visit—and, in a further step, those with baseline cardiovascular disease. (A9) Under the strict outcome definition, we counted events by the source of the first record, repeated the Model 3 estimate with a 3-year landmark, and refitted it by baseline BP below or at and above 140/90 mmHg. (A10) Because the 15 interval estimates share participants across visit pairs, we re-estimated the decay model in 500 bootstrap resamples of participants, and we compared baseline characteristics between participants with complete Model 3 data and those excluded for missing covariates.

Analyses used R 4.5 (data.table, readr, lme4, survival; Fine–Gray models with survival::finegray).

Sex was included as a covariate in all adjusted models. Sex-stratified analyses were not specified in the protocol and were added post hoc (A6).

Data access and responsibility. Xuefeng Lai had full access to all the data in the study and takes responsibility for its integrity and the data analysis.

## Results

### Participants

Of 502,401 participants, 456,864 had a valid automated pair at I0, and 39,699 had valid pairs at both I0 and I2, a median of 9.4 years apart (IQR, 7.5–10.8) (Figure 1). At I0, mean SBP was 137.8 mmHg and mean ΔSBP was −3.9 mmHg. The SD of ΔSBP (9.1 mmHg) exceeded the 6.4 mmHg expected from device error alone. Participants with both visits were slightly younger, had lower BP, and used less BP-lowering medication than the whole cohort (Table 1).

**Figure 1.**
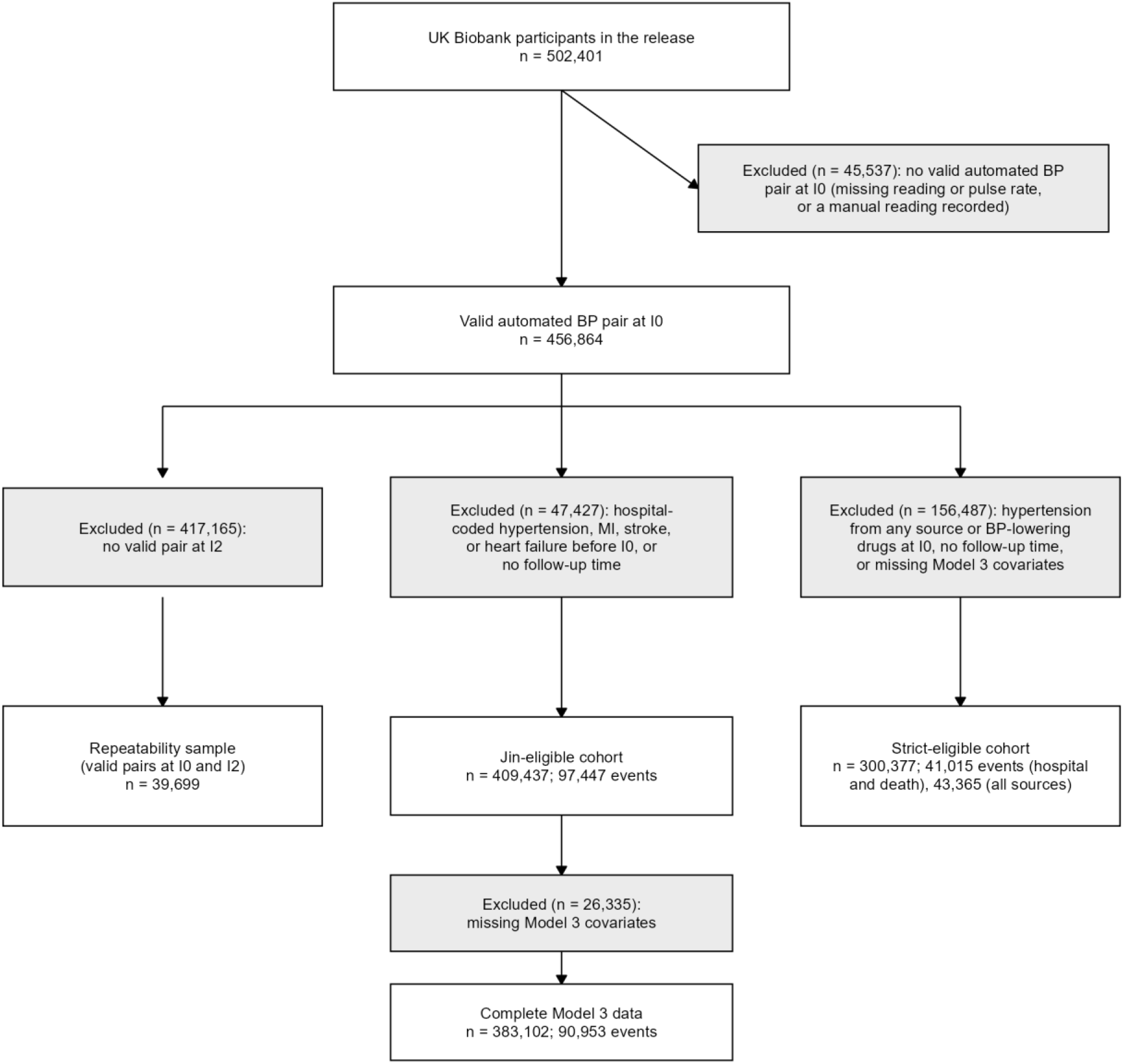
Participant flow: UK Biobank release (n = 502,401) → valid automated pair at I0 (n = 456,864) → valid pairs at I0 and I2, the repeatability sample (n = 39,699); and from the valid I0 pairs → Jin-eligible cohort (n = 409,437; 97,447 events), of whom 383,102 (90,953 events) had complete Model 3 data, and the strict-eligible cohort (n = 300,377; 41,015 events with the hospital and death outcome, 43,365 with all sources).

**Table 1.** Characteristics of the analysis samples at baseline (I0)

| Sample | n | Age, y | Women, % | BMI, kg/m<sup>2</sup> | SBP, mmHg | ΔSBP, mean (SD) | ΔPR, bpm | BP drugs, % |
|---|---|---|---|---|---|---|---|---|
| Valid automated pair at I0 | 456,864 | 56.5 | 54.3 | 27.4 | 137.8 | −3.9 (9.1) | −0.5 | 20.7 |
| Valid pairs at I0 and I2 | 39,699 | 55.2 | 51.2 | 26.7 | 135.3 | −3.6 (8.8) | −0.3 | 14.2 |

### Repeatability (primary analysis)

The ICC of ΔSBP across visits was 0.054 (95% CI, 0.043–0.064; Figure 2), and the mixed-model estimate was identical to 3 decimals. The ICC was 0.041 after adjustment for age and BP level and 0.055 when restricted to common devices; ICCs of the other measures were similarly low (Table 2). ΔSBP and ΔPR at I0 were weakly correlated (r=0.065; 95% CI, 0.062–0.068). Because the pre-specified gate was not met, nocturnal arousal and reactivity were not tested as exposures.

**Figure 2.**
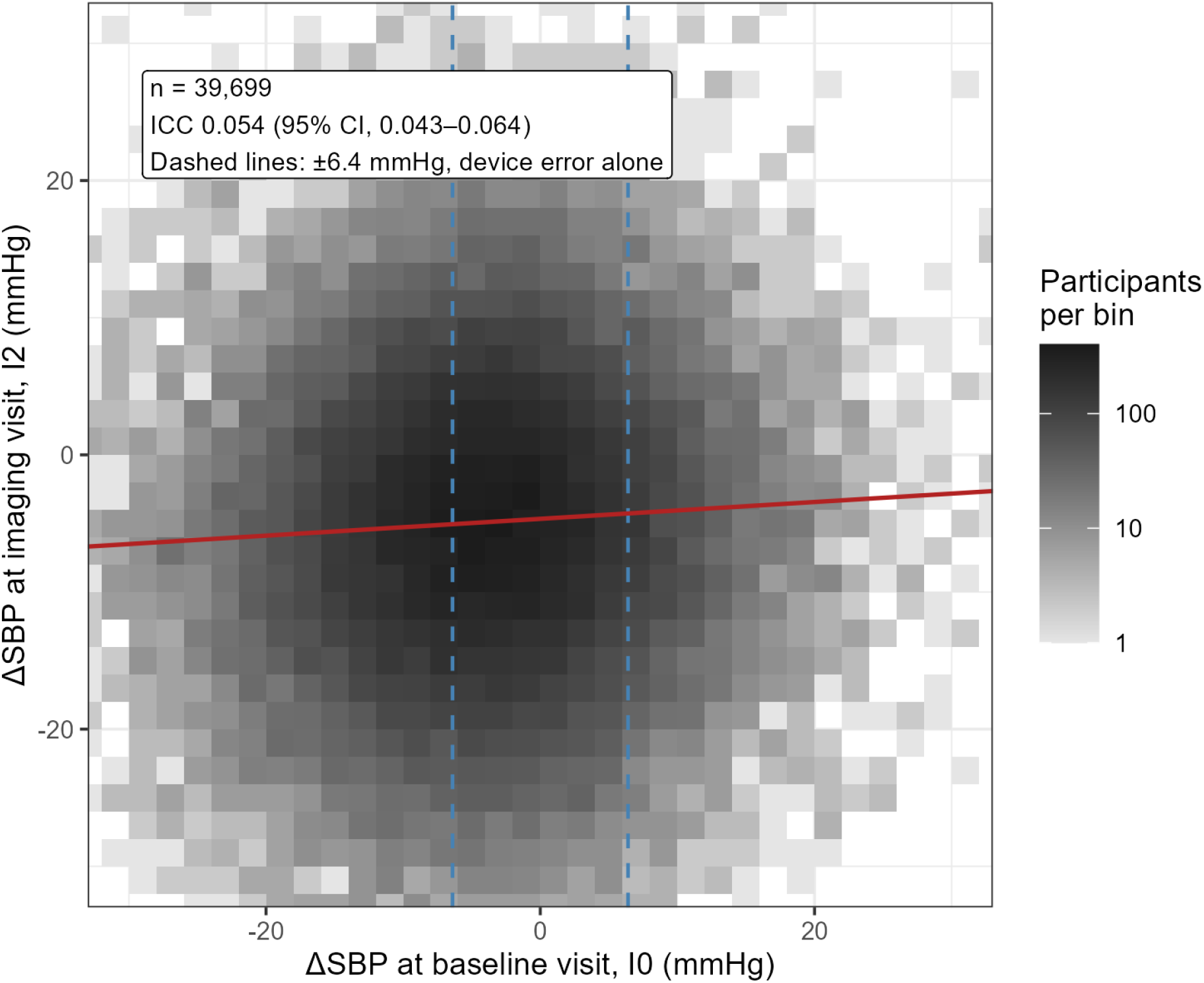
Repeatability of ΔSBP: ΔSBP at I0 against ΔSBP at I2 in 39,699 participants (2-mmHg bins, counts on a log scale), with the least-squares line and dashed lines at ±6.4 mmHg, the range expected from device error alone; ICC 0.054 (95% CI, 0.043–0.064).

**Table 2.** Within-person repeatability between I0 and I2, a median of 9.4 years apart (n = 39,699)

| Measure | ICC (95% CI) |
|---|---|
| ΔSBP (primary) | 0.054 (0.043–0.064) |
| ΔSBP, adjusted for age and mean SBP | 0.041 (0.031–0.052) |
| ΔSBP, devices with ≥ 500 readings (n = 39,126) | 0.055 (0.044–0.065) |
| ΔDBP | 0.039 (0.029–0.050) |
| ΔPR | 0.056 (0.045–0.067) |
| Composite reactivity score | 0.068 (0.057–0.079) |
| \|ΔSBP\| | 0.059 (0.049–0.069) |

### Replication and decomposition of Jin et al

Under the Jin definitions, 409,437 participants were eligible (published, 416,922), and 97,447 developed hypertension over a median follow-up of 12.1 years (IQR, 11.2–13.0; 4.47 million person-years). Our unadjusted and Model 2 HRs for the top versus bottom |ΔSBP| quartile reproduced the published estimates (Table 3, Figure 3), but our fully adjusted Model 3 did not: 1.02 (95% CI, 1.00–1.04) versus the published 1.19 (1.17–1.21). Baseline BP accounted for the difference. |ΔSBP| rose with BP level: mean SBP was 134.8, 135.8, 137.9, and 143.4 mmHg across the 4 quartiles (Spearman ρ between |ΔSBP| and mean SBP, 0.17), and BP-lowering drugs were used by 18.1% in the bottom and 25.6% in the top quartile (Supplementary Table S2, Figure S1). Model 3 without SBP and DBP gave 1.20 (1.18–1.22), matching the published fully adjusted estimate, and adding only SBP and DBP to Model 2 reduced the HR from 1.24 to 1.04. Under the strict definition, which also excludes people with treated or self-reported hypertension at baseline, the fully adjusted HR was 0.97 (0.95–1.00).

**Figure 3.**
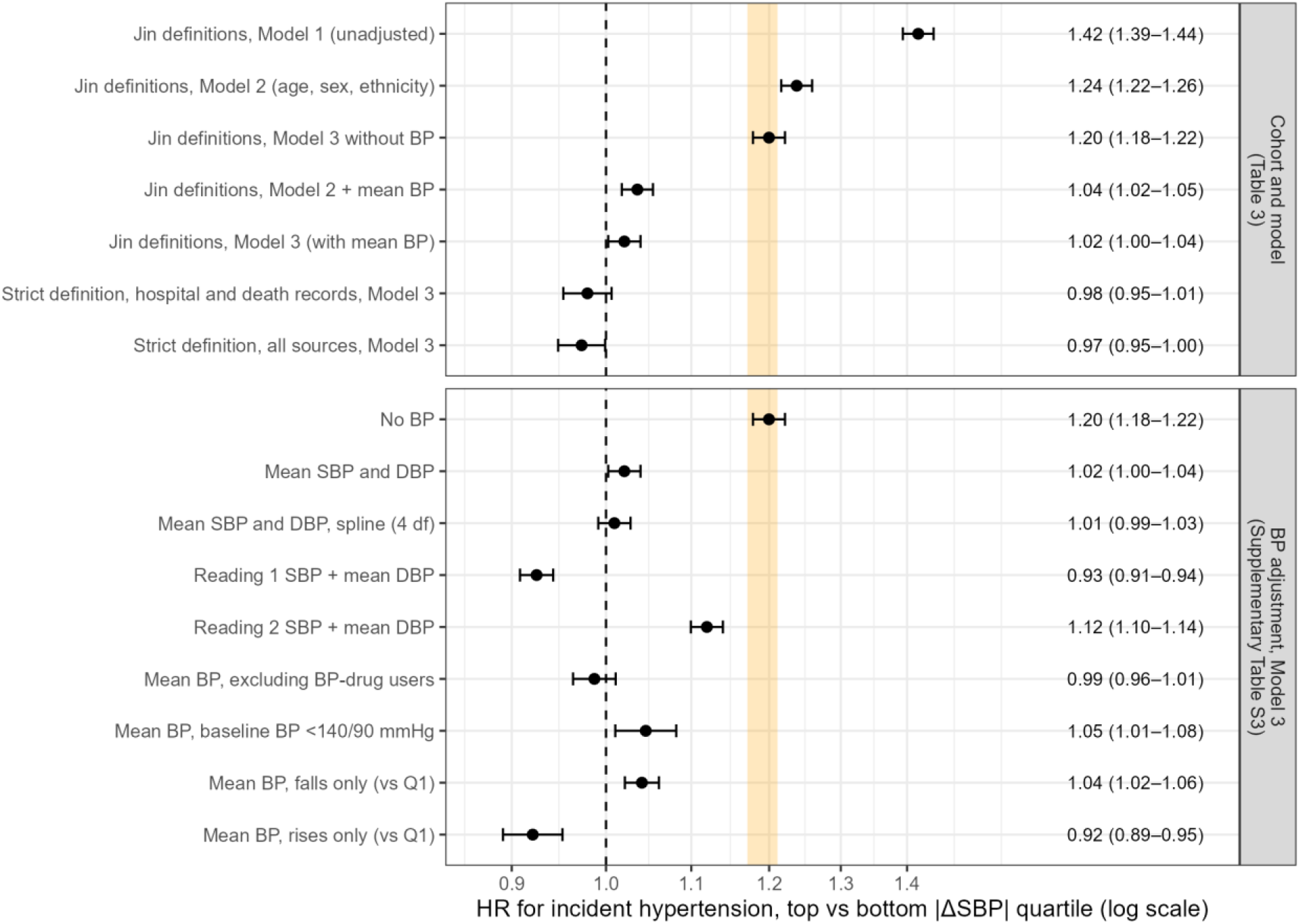
Decomposition of the published association: HR for incident hypertension, top vs bottom |ΔSBP| quartile, by cohort definition and model (Table 3; upper panel) and by BP adjustment and sensitivity analysis (Supplementary Table S3; lower panel). The shaded band is the published fully adjusted estimate (1.17–1.21); log scale.

**Table 3.** Incident hypertension, top vs bottom quartile of |ΔSBP| at I0.

| Population and model | n | Events | HR (95% CI) | Published (Jin 2026 [4]) |
|---|---|---|---|---|
| Jin definitions, Model 1 (unadjusted) | 409,437 | 97,447 | 1.42 (1.39–1.44) | 1.40 (1.37–1.42) |
| Jin definitions, Model 2 (age, sex, ethnicity) | 409,437 | 97,447 | 1.24 (1.22–1.26) | 1.22 (1.20–1.24) |
| Jin definitions, Model 3 without baseline BP | 383,102 | 90,953 | 1.20 (1.18–1.22) | — |
| Jin definitions, Model 2 + baseline SBP and DBP | 409,437 | 97,447 | 1.04 (1.02–1.05) | — |
| Jin definitions, Model 3 (fully adjusted) | 383,102 | 90,953 | 1.02 (1.00–1.04) | 1.19 (1.17–1.21) |
| Strict definitions, Model 3 | 300,377 | 43,365 | 0.97 (0.95–1.00) | — |
| Strict definitions, Model 3, hospital and death records only | 300,377 | 41,015 | 0.98 (0.95–1.01) | — |

### Sensitivity analyses under the Jin definitions

The HR was 1.01 (0.99–1.03) with baseline BP modeled as a spline (4 df) and 0.99 (0.96–1.01) after excluding BP-drug users (Supplementary Table S3). Per 5 mmHg of |ΔSBP|, the HR was 1.06 (1.06–1.07) without and 1.006 (1.001–1.010) with BP adjustment. Two estimates departed slightly from 1. Among participants with baseline BP below 140/90 mmHg, the HR was 1.05 (1.01–1.08). By direction of change, large falls from reading 1 to reading 2 gave 1.04 (1.02–1.06) and large rises 0.92 (0.89–0.95). With mean BP fixed, a fall implies a higher first reading and a rise a higher second reading. These opposite signs therefore reflect the same coupling as the reading 1 and reading 2 adjustments (0.93 and 1.12) and suggest that the first reading carries at least as much prognostic information as the second.

#### Adjustment as in the original study (post hoc)

After our analyses, the authors of the original study told us that Model 3 adjusted for the lower of the 2 readings, with SBP and DBP each in 3 categories. With this adjustment the HR was 1.20 (1.18–1.22), overlapping the published 1.19 (1.17–1.21) and almost identical to the model without BP (Supplementary Table S4). The lower reading was similar across |ΔSBP| quartiles (mean 133.5 to 134.5 mmHg), whereas the mean rose from 134.3 to 142.9 mmHg and the higher reading from 135.1 to 151.4 mmHg. The second reading was the lower one in 65.6% of participants overall and in 80.8% of those in the top quartile, consistent with the figures the authors reported. Our cohort excluded visits with a manual reading, which the original study used when an automated reading was missing.

### Robustness analyses (protocol amendment 2)

All four decision rules, written before the analyses were run, were met, the R1 rule narrowly (upper limit 1.098 against 1.10).

### Repeatability at shorter intervals (R2)

Across the 5 visit pairs with at least 1,000 participants, the ICC of ΔSBP ranged from 0.054 to 0.095 (Table 4). It was higher at intervals of about 4 years (I0–I1, 0.095; I1–I2, 0.089) than at about 10 years (I0–I2, 0.054; I0–I3, 0.058), and the upper 95% limits at I0–I1 (0.110), I1–I2 (0.111), and I2–I3 (0.103) exceeded 0.10. At the shortest interval (I2–I3, median 2.3 years), the ICC was 0.066 (95% CI, 0.032–0.103), below the 0.10 threshold. Modeled across 15 interval-specific estimates (post hoc, A3), the ICC of ΔSBP fell by 0.005 per year and extrapolated to 0.107 (0.090–0.125) at zero interval, or 0.114 (0.089–0.140) under exponential decay (Supplementary Figure S2); because the 15 estimates share participants across visit pairs, the decay fit was repeated in 500 participant-level bootstrap resamples, giving a yearly change of −0.005 (95% CI, −0.007 to −0.003) and a zero-interval ICC of 0.107 (0.089–0.125) (post hoc, A10). The positive controls, mean SBP and mean pulse rate, had ICCs of 0.53 to 0.68 over the same pairs, 7 to 10 times higher, and mean SBP extrapolated to 0.73. Every ΔSBP ICC exceeded the 95th percentile of its permutation null (0.008–0.028), so a small stable component exists. The random-intercept model over all visits (53,526 participants, 117,113 visits) gave an ICC of 0.069.

**Table 4.** Repeatability of ΔSBP by interval between visits.

| Visit pair | n | Median interval, y | ΔSBP ICC (95% CI) | Mean SBP ICC | Mean PR ICC |
|---|---|---|---|---|---|
| I2–I3 | 3,390 | 2.3 | 0.066 (0.032–0.103) | 0.68 | 0.64 |
| I1–I2 | 7,300 | 3.9 | 0.089 (0.066–0.111) | 0.64 | 0.61 |
| I0–I1 | 18,616 | 4.4 | 0.095 (0.080–0.110) | 0.67 | 0.65 |
| I0–I2 | 39,699 | 9.4 | 0.054 (0.043–0.064) | 0.56 | 0.53 |
| I0–I3 | 4,416 | 11.3 | 0.058 (0.030–0.090) | 0.57 | 0.54 |
| I1–I3 | 814 | — | not estimated (n < 1,000) | — | — |

### BP from a different visit (R1)

With BP and covariates from the next visit, the HR for the top versus bottom quartile of |ΔSBP| at I0 was 0.99 (0.89–1.10; upper limit 1.098) with I1 BP and 1.01 (0.90–1.14) with I2 BP (Table 5). Pooled, the 2 analyses gave 1.00 (0.92–1.09; 41,622 person-records, 4,725 events), or 1.02 (0.94–1.11) when people in both were counted once (post hoc, A2). In the same subsamples, adjustment for the coupled I0 BP gave 0.91 in both. In the full Jin cohort, regression calibration of I0 BP (calibration sample n=45,174; R² 0.40 for SBP and 0.34 for DBP) changed the HR from 1.02 (1.00–1.04) to 1.01 (0.99–1.03). One analysis was discordant: with |ΔSBP| measured at the imaging visit and follow-up from there, the HR was 1.19 (1.06–1.34) with BP from I0 and 1.16 (1.03–1.31) with BP from the same visit.

**Table 5.**
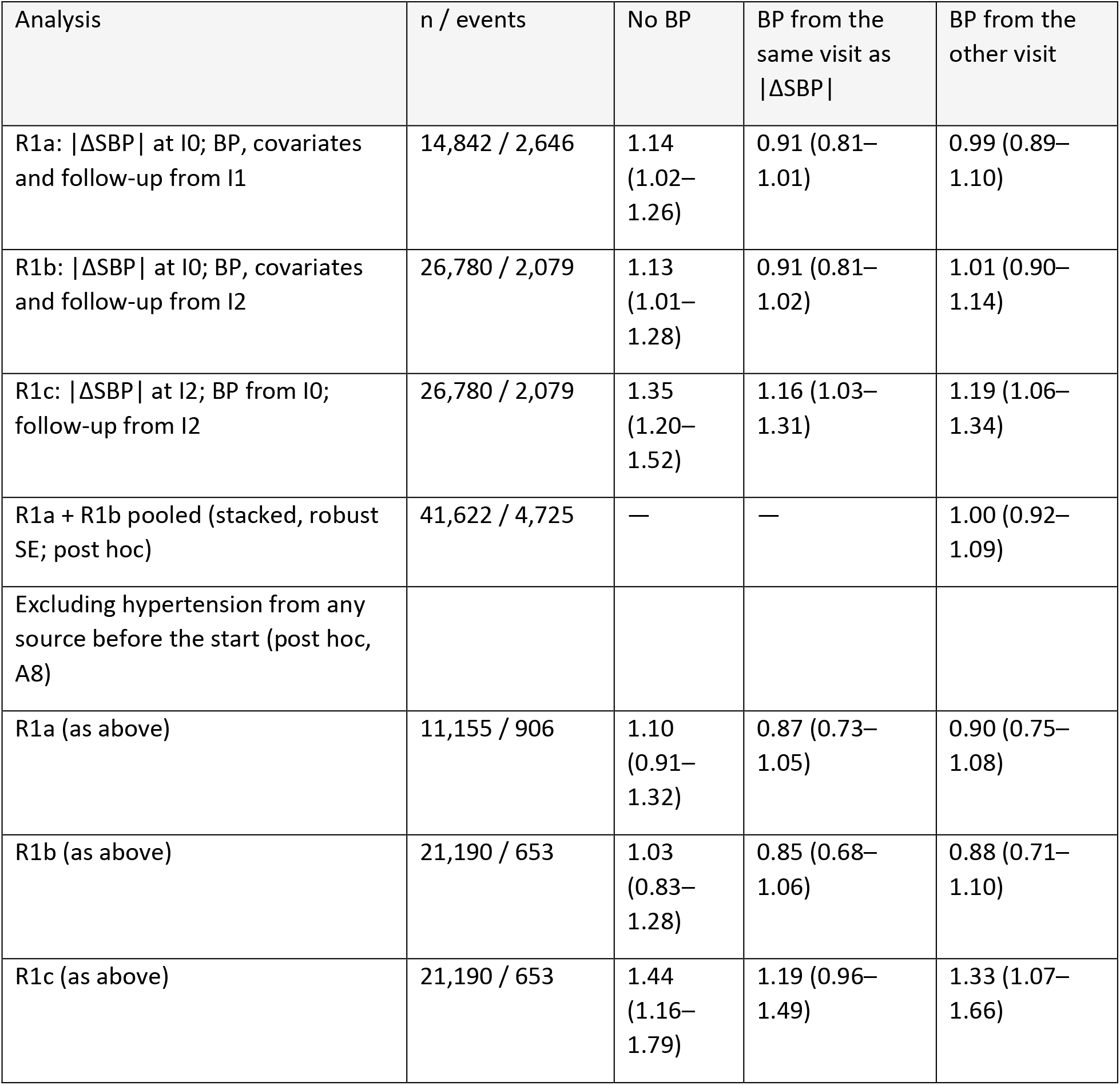
Incident hypertension, top vs bottom |ΔSBP| quartile, by source of the BP adjustment. The last rows repeat each analysis after also excluding hypertension from any source before the start of follow-up (post hoc, A8; a further exclusion of baseline cardiovascular disease is in the Supplemental Material)

| Analysis | n / events | No BP | BP from the same visit as \|ΔSBP\| | BP from the other visit |
|---|---|---|---|---|
| R1a: \|ΔSBP\| at I0; BP, covariates and follow-up from I1 | 14,842 / 2,646 | 1.14 (1.02–1.26) | 0.91 (0.81–1.01) | 0.99 (0.89–1.10) |
| R1b: \|ΔSBP\| at I0; BP, covariates and follow-up from I2 | 26,780 / 2,079 | 1.13 (1.01–1.28) | 0.91 (0.81–1.02) | 1.01 (0.90–1.14) |
| R1c: \|ΔSBP\| at I2; BP from I0; follow-up from I2 | 26,780 / 2,079 | 1.35 (1.20–1.52) | 1.16 (1.03–1.31) | 1.19 (1.06–1.34) |
| R1a + R1b pooled (stacked, robust SE; post hoc) | 41,622 / 4,725 | — | — | 1.00 (0.92–1.09) |
| Excluding hypertension from any source before the start (post hoc, A8) |  |  |  |  |
| R1a (as above) | 11,155 / 906 | 1.10 (0.91–1.32) | 0.87 (0.73–1.05) | 0.90 (0.75–1.08) |
| R1b (as above) | 21,190 / 653 | 1.03 (0.83–1.28) | 0.85 (0.68–1.06) | 0.88 (0.71–1.10) |
| R1c (as above) | 21,190 / 653 | 1.44 (1.16–1.79) | 1.19 (0.96–1.49) | 1.33 (1.07–1.66) |

### Equivalence (post hoc, A1)

With BP from the baseline visit, the 90% CIs lay within the primary margin of 1.05: mean BP, 1.005–1.036; spline, 0.994–1.025; regression-calibrated BP, 0.997–1.028; per 5 mmHg, 1.001–1.010. With BP from another visit, neither R1a (90% CI, 0.903–1.079) nor R1b (0.918–1.122) was equivalent within either margin, and the pooled estimate was equivalent within 1.10 (0.929–1.077) but not within 1.05 (Supplementary Table S5). Free of coupling, the data therefore exclude an HR above about 1.08 but cannot exclude a small effect.

### Added predictive value (R3)

In the Jin Model 3 cohort, adding |ΔSBP| quartile to the BP-adjusted model did not change discrimination, calibration, or net benefit (Table 6, Supplementary Figure S3). The continuous NRI was 0.135 (0.122–0.151). We do not read this as improvement: the NRI is not among the measures recommended for evaluating survival prediction models [16], and here it coexisted with no change in C, AUC, or Brier score. Both models were calibrated overall (observed to expected 10-year risk, 1.00) but overestimated risk in the lowest decile of predicted risk (predicted 3.4%, observed 1.3%) and underestimated it in deciles 6 to 9 (by up to 4.5 percentage points). Adding |ΔSBP| did not change calibration (ICI 0.024 in both; post hoc, A7; Supplementary Figure S4).

**Table 6.** Added value of |ΔSBP| quartile over the BP-adjusted Model 3.

| Metric | Model 3 | Model 3 + \|ΔSBP\| | Difference (95% CI) |
|---|---|---|---|
| Harrell's C | 0.7594 | 0.7594 | 0.000001 (−0.00002 to 0.00002) |
| AUC at 10 years (IPCW) | 0.7934 | 0.7934 | 0.00004 (−0.00001 to 0.00008) |
| Brier score at 10 years | 0.13023 | 0.13022 | −0.00001 (CI includes 0) |
| Continuous NRI (events / non-events) | — | — | 0.135 (0.122–0.151) (0.060 / 0.075) |
| Largest net-benefit gain over thresholds | — | — | 0.0003 |

### Multiverse (R4)

Across 60 specifications, the median HR was 0.98 among BP-adjusted specifications and 1.19 among those without BP (Figure 4). All specifications without BP exceeded 1.10. Among BP-adjusted specifications, 8.3% exceeded 1.10, all of them adjusted for the second reading alone (range 1.08–1.12 for that choice); adjustment for the first reading alone gave 0.87 to 0.94. The reading chosen to represent BP therefore set the direction of the estimate, as expected from coupling.

**Figure 4.**
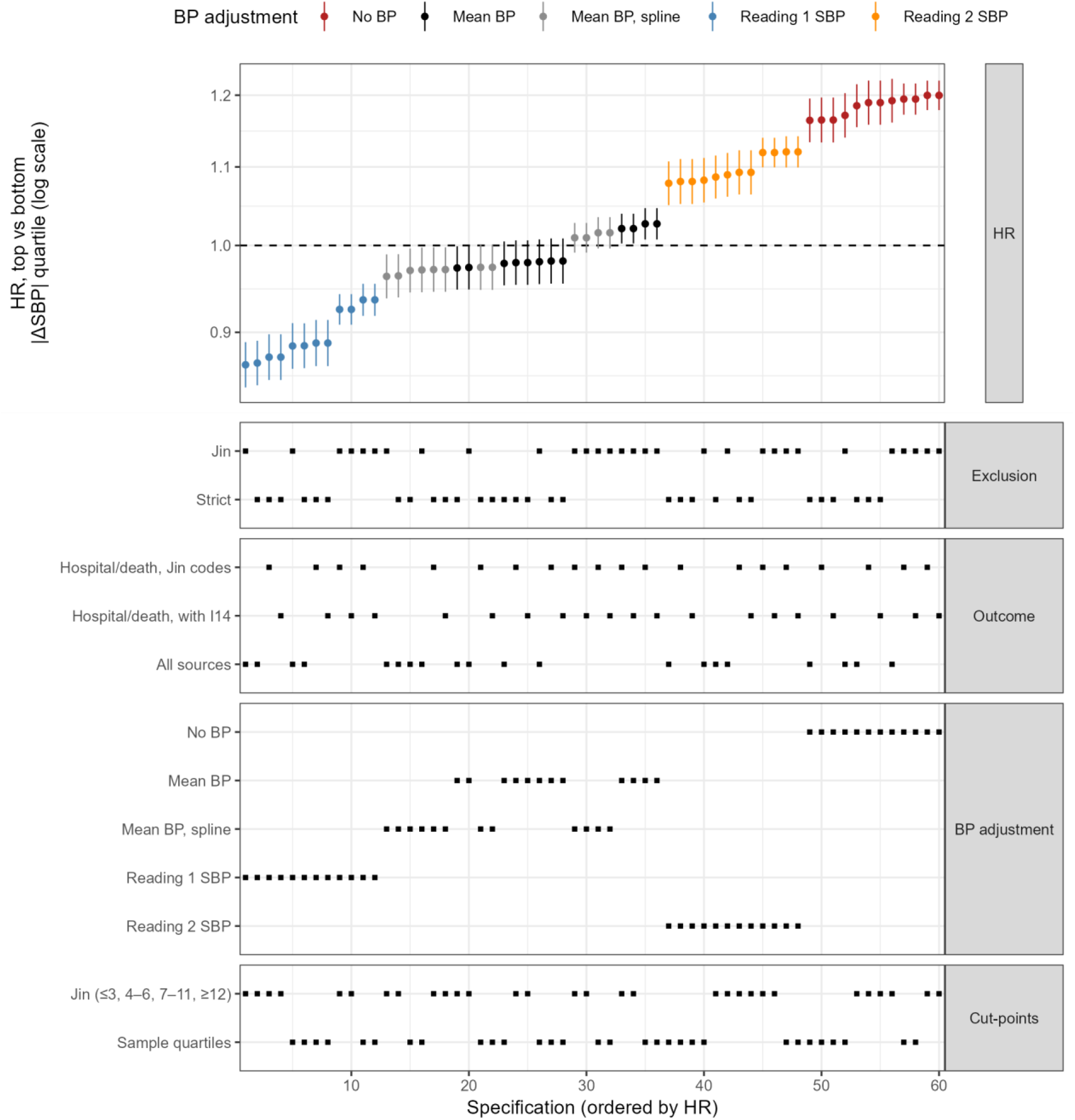
Specification curve of the 60-model multiverse (R4): HR for the top vs bottom |ΔSBP| quartile in each specification, ordered by HR and coloured by BP adjustment (upper panel), with the exclusion rule, outcome definition, BP adjustment, and quartile cut-points of each specification (lower panel); log scale.

### Coupling simulation

With no effect of |ΔSBP| on the outcome, the simulation reproduced the main features of the real data (Supplementary Table S6, Figure S5). In scenario B, the top-versus-bottom quartile HR was 1.24 without BP adjustment, close to the published 1.19; 0.81 with adjustment for reading 1; 1.22 for reading 2; 1.01 for the mean; and 1.00 for true usual SBP. Scenario A showed that the unadjusted association requires error that grows with BP (HR 1.02), whereas the reversal between reading 1 and reading 2 does not (0.80 vs 1.23). Scenario C showed that the reversal requires a systematic fall from the first to the second reading: without it, both single-reading adjustments gave 0.93. The simulation did not reproduce one feature of the real data. With mean BP fixed, it gave 1.00 for large falls and 1.08 for large rises, whereas the data gave 1.04 and 0.92. Because both simulated readings carry the same information about usual BP, the reversed pattern in the data suggests that the first reading carries more information about future hypertension than the second. In rows added after the original authors’ reply, adjustment for the lower of the 2 readings gave 1.29 to 1.37 across scenarios (1.22 to 1.33 in 3 categories), adjustment for the higher reading gave 0.73 to 0.76, and the mean in 3 categories gave 0.98 to 1.07; the original rows were reproduced exactly.

### Simulation with an effect of alerting (post hoc, A4)

When each person’s alerting offset itself raised the risk of hypertension (scenario D), mean adjustment did not remove that effect. The mean-adjusted HR rose with the size of the effect, from 1.01 with none to 1.04 at γ = 0.10 (HR about 1.1 per SD of the offset) and 1.15 at γ = 0.50, and at every effect size it was close to the HR adjusted for true usual SBP (1.01, 1.04, and 1.16) (Supplementary Table S7, Figure S6). With BP from another visit, the HR was 1.03, 1.06, and 1.20. The observed mean-adjusted HR of 1.02 (upper limit 1.04) is thus compatible with γ up to about 0.10; results were similar with an offset SD of 4 mmHg. Adjustment for both true usual SBP and the offset gave 1.00 to 1.02 in every scenario, so |ΔSBP| carried no information beyond them. Scenario D reproduced the single-reading adjustments poorly (reading 1, 0.82–0.90; reading 2, 1.21–1.37; observed 0.93 and 1.12), so it supports the direction of the argument rather than a quantitative fit. The simulated Spearman correlation between |ΔSBP| and mean SBP was 0.13, of similar size to the observed 0.17, and the pattern was unchanged with reading-error SDs of 4.5 to 8 mmHg and alerting offsets of 2 to 6 mmHg.

### Exploratory analyses

(N1) In a Cox model containing both readings, reading 1 was more strongly associated with incident hypertension than reading 2: HR per 10 mmHg 1.13 (1.12–1.14) versus 1.07 (1.06–1.08); ratio 1.06 (1.04–1.07), P<10⁻¹⁴. The direction was the same at I2 (1.14 vs 1.09; ratio 1.05, 0.96–1.14). A model with reading 1 alone discriminated slightly better than one with reading 2 alone (C 0.7588 vs 0.7574 at I0; 0.7355 vs 0.7337 at I2), and the mean of both was best (0.7594 and 0.7362).

(N2) The coupling signature replicated with I1 or I2 as baseline: at every visit, the HR rose in the order reading 1, mean, reading 2 (I1: 0.94, 1.10, 1.29; I2: 1.04, 1.16, 1.30; Supplementary Table S8). Unlike at I0, the mean-adjusted HR stayed above 1 at the later visits: 1.10 (1.00–1.22) at I1 and 1.16 (1.03–1.30) at I2.

(N3) In the same 26,780 imaging-visit participants, with follow-up from I2 and I2 mean BP in the model, |ΔSBP| measured at I0 gave an HR of 1.01 (0.90–1.14) and |ΔSBP| measured at I2 gave 1.16 (1.03–1.31). Truncating the I0 analysis at 3.3 years, the median follow-up from I2, gave 1.03 (1.00–1.07); restricting it to people who later attended imaging gave 0.91 (0.85–0.98). The fall from reading 1 to reading 2 was larger and more variable at I2 than at I0 (mean −4.9 vs −3.9 mmHg; SD 10.0 vs 9.1).

(N4) At I0, the mean-BP-adjusted HR was 1.00 (0.95–1.06) below age 50, 0.99 (0.96–1.03) at 50 to 59, and 1.03 (1.01–1.06) at 60 or older (P for interaction=0.20). In participants aged 60 or older with follow-up truncated at 3.3 years, the HR was 1.16 (1.11–1.21) without BP and 1.04 (1.00–1.09) with mean BP, smaller than the 1.16 (1.03–1.30) at I2 but with overlapping intervals. Adding |ΔSBP| quartile to Model 3 plus mean BP did not improve discrimination with any visit as baseline: ΔC 0.000001 (−0.00002 to 0.00002) at I0, 0.0003 (−0.0002 to 0.0007) at I1, and 0.0007 (−0.0001 to 0.0016) at I2.

### Additional post hoc analyses

Treating the 13,333 deaths before hypertension as a competing event did not change the estimates (Fine–Gray HR 1.20 [1.18–1.22] without BP and 1.02 [1.00–1.04] with mean BP; A5). By sex (A6; Supplementary Table S9), the ICC of ΔSBP between I0 and I2 was 0.049 (0.035–0.063) in women and 0.059 (0.044–0.073) in men (P for difference=0.36). The mean-BP-adjusted HR was 1.02 (0.99–1.04) in women and 1.03 (1.00–1.06) in men (P for interaction=0.57), and without BP it was 1.20 in both (P=0.69). With BP from I1, the HR was 0.92 (0.78–1.08) in women and 1.05 (0.91–1.21) in men (P for interaction=0.045); this was the only nominal difference among the 3 interaction tests, and both intervals included 1. Excluding participants with hypertension from any source before the start of follow-up, including self-reported disease and BP-lowering treatment (about a fifth of each later-visit cohort), did not remove the residual association seen when the imaging visit was the baseline: the HR was 1.19 (0.96–1.49) with same-visit BP and 1.33 (1.07–1.66) with baseline BP, whereas the first-repeat-visit analog gave 1.02 and 1.07 and the baseline-exposure analyses gave 0.88 to 0.90 (A8; Table 5 and Supplementary Table S10). At the imaging visit the top |ΔSBP| quartile had higher mean SBP, more reported BP-lowering treatment, and shorter follow-up than the bottom quartile (Supplementary Table S11). Under the strict outcome definition (A9; Supplementary Table S12), 91% of events came from hospital or death records; the Model 3 HR was unchanged with a 3-year landmark (0.97, 0.95–1.00) and was 0.98 (0.93–1.02) below and 0.96 (0.93–0.99) at or above 140/90 mmHg at baseline. Participants excluded for missing covariates closely resembled those included (all standardized differences ≤0.12; A10; Supplementary Table S13).

## Discussion

In nearly 40,000 adults measured twice a median of 9.4 years apart, the difference between 2 consecutive clinic systolic readings was almost entirely within-person variation (ICC 0.054). Repeatability was somewhat higher over about 4 years (0.09 to 0.10) and extrapolated to about 0.11 at zero interval, whereas BP level was 7 to 10 times more repeatable; true change between visits therefore lowers the ICC but does not explain why it is low. In about 400,000 adults, the association of a large 2-reading difference with new hypertension was close to null once BP level was taken into account. With BP from a different visit, which is free of coupling, the pooled HR was 1.00 (0.92–1.09), which makes an HR above 1.10 unlikely but does not exclude a smaller effect. The difference added nothing to prediction.

Our crude and partly adjusted estimates closely matched those of Jin et al. We asked the corresponding author which BP variable was used, and the authors replied that Model 3 adjusted for the lower of the 2 readings, with SBP (<120, 120–139, ≥140 mmHg) and DBP (<70, 70–89, ≥90 mmHg) each entered as 3 categories (S. Bae, personal communication, 11 November 2026; cited with permission). With this definition we reproduced their fully adjusted estimate: 1.20 (1.18–1.22) versus the published 1.19 (1.17–1.21). This adjustment hardly changed the estimate from the model without BP (1.20), because the lower reading barely differed across |ΔSBP| quartiles (mean 133.5 to 134.5 mmHg), whereas the mean rose from 134.3 to 142.9 mmHg. The lower reading equals the mean minus half of |ΔSBP|, so a person in the top quartile who shares a lower reading with a person in the bottom quartile has a higher average BP. The choice of BP variable therefore moves the estimate mechanically: 1.20 with the lower reading, 1.02 with the mean, and 0.88 with the higher reading; in the multiverse, 0.87 to 0.94 with reading 1 alone and 1.08 to 1.12 with reading 2 alone. In the simulation with no true effect, adjustment for the lower reading gave HRs of 1.29 to 1.37 (1.22 to 1.33 with 3 categories) and for the higher reading 0.73 to 0.76 (Supplementary Table S6). This is a form of the mathematical coupling long described for analyses of a baseline value and its change [17,18]. The authors argued that the lower reading best approximates resting BP and that adjustment for the mean is overadjustment, because the mean contains half of the exposure. The lower reading contains the exposure as well, with the opposite sign; only BP measured at another visit is free of it, and with that adjustment the pooled HR was 1.00 (0.92– 1.09). The overadjustment argument also implies that mean adjustment would hide a real effect of the alerting response. In a simulation in which the alerting offset itself raised risk, it did not: the mean-adjusted HR rose with the size of the effect and stayed close to the HR adjusted for true usual BP, and the observed 1.02 was compatible only with an alerting effect of at most about 10% higher hazard per SD of the offset. The premise that the higher reading is inflated by alerting also fits poorly with our finding that reading 1 carried more prognostic information than reading 2. The underlying mechanism is simple: larger differences occur at higher BP, and higher BP predicts hypertension.

These BP-adjusted null results agree with most earlier cohorts. In NHANES III, NHANES 1999 to 2012, and a Thai community cohort, within-visit variability of 3 readings was associated with mortality or cardiovascular outcomes before, but not after, adjustment for age, BP level, and other covariates [6,9,19]. In the Minhang Study, variability at a single visit was not retained after adjustment [20]. Positive reports were weak and mostly diastolic [7,8]. Cross-sectionally, within-visit variability rises with age, BP level, and cardiometabolic risk factors [21–23], as expected if its prognostic signal is largely borrowed from BP level and age. In contrast, the Minhang Study found that variability that was high at all 3 visits within 6 months remained associated with mortality [20]. With an ICC of about 0.05 over several years, consistently high variability would be uncommon in UK Biobank, and our visits were too far apart to test this directly.

The 2-reading difference is not pure instrument error: its SD (9.1 mmHg) exceeds the 6.4 mmHg expected from device error alone. Measurement error is nonetheless large even under ideal conditions; with 2 trained observers, repeated auscultatory systolic readings varied with an SD of 4.9 mmHg, mostly because of the measurement method itself [24]. The remaining variation does not persist within individuals. It behaves like a momentary state, shaped by posture, the preceding interview, breathing, and cuff effects, rather than a trait, and its weak correlation with the change in pulse rate argues against a strong sympathetic alerting component at the population level.

The study makes 3 contributions, which we offer as a methodological caution with a clinical recommendation rather than as a claim about mechanism (Table 7). The first is methodological: when an index is computed from the same readings as the BP used to adjust for it, the adjusted estimate depends on which reading represents BP. The causal diagram (Figure 5) and simulation show that, with no true effect, adjustment for reading 1 or reading 2 yields HRs of about 0.8 and 1.2, and that this reversal requires only a systematic fall from the first to the second reading, which is seen in most population and clinic samples [25–27]. The real data showed the same reversal (0.93 vs 1.12), and the estimate was about 1 whenever BP came from the mean or from another visit. The same problem applies to any within-visit index, including the SD or coefficient of variation of a few readings, which previous studies adjusted for mean BP without examining coupling [6–8]. The second concerns repeatability: the difference has an ICC of 0.05 to 0.10 at intervals of 2 to 11 years, declining with interval and about 0.11 when extrapolated to zero, against 0.53 to 0.68 for BP level, so it is mostly state variation with a small stable component. The third is clinical: adding the difference to a BP-based model changed neither discrimination nor net benefit.

**Figure 5.**
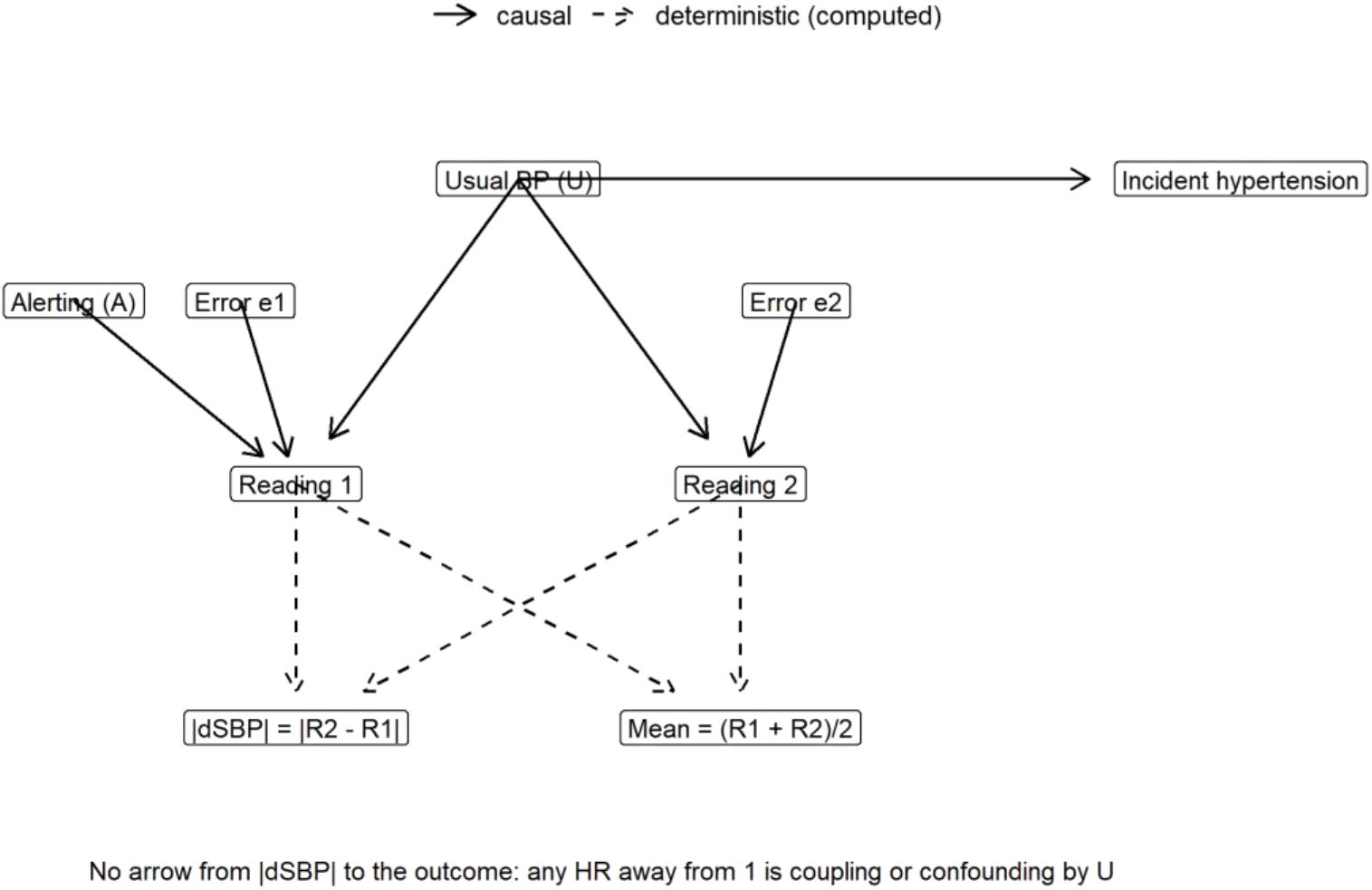
Causal diagram of mathematical coupling: usual BP, alerting offset, measurement errors, the two readings, and |ΔSBP| and mean BP as computed quantities.

**Table 7.** This study compared with previous studies of within-visit BP difference or variability.

| Study | Population (n) | Within-visit measure | BP adjustment | Repeatability across visits | Coupling examined | Added predictive value | Main finding |
|---|---|---|---|---|---|---|---|
| Muntner 2012 [6] | NHANES III, US adults (15,317) | SD of 3 readings | Mean SBP | Spearman r 0.09 (home interview vs examination visit) | No | Not reported | No association with mortality after adjustment |
| Papaioannou 2020 [7] | NHANES, US adults (24,969) | SD, CV and maximum difference of 3 readings | Mean SBP and DBP | Not reported | No | NRI 0.45 (logistic model) | Diastolic variability associated with mortality |
| Hanchaiphiboolkul 2022 [9] | TESS, adults aged 45–80 y, Thailand (19,614) | Maximum absolute difference of 3 readings | Mean BP and other covariates | Not reported | No | Not reported | Association with all-cause and stroke mortality not retained after adjustment |
| Zhou 2026 [8] | Adults aged ≥ 65 y, China (6,711) | Indices of 3 readings | Not stated in abstract | Not reported | No | Not reported | Diastolic indices associated with mortality and events (HR 1.03–1.09 per SD) |
| Jin 2026 [4] | UK Biobank, no hypertension (416,922) | \|reading 2 − reading 1\| | Lower of 2 readings, SBP and DBP in 3 categories (authors' reply) | Not reported | No | Not reported | HR 1.19 for new hypertension, top vs bottom quartile |
| This study | UK Biobank (456,864; 39,699 with a repeat visit) | Signed and absolute reading 2 − reading 1 | None, mean, spline, reading 1, reading 2, other visit, regression-calibrated | ICC 0.05–0.10 at 5 intervals (2–11 y), with positive controls and permutation null | Yes: causal diagram, simulation, BP from another visit | C, AUC, Brier, NRI, net benefit | Mostly state variation; no added value; sign of adjusted HR set by the reading chosen |

The first reading carried more prognostic information than the second. Adjustment for the second reading alone left a larger residual HR (1.12) than adjustment for the first left in the opposite direction (0.93). With mean BP fixed, large falls, which imply a higher first reading, were associated with slightly higher risk (1.04) and large rises with lower risk (0.92), the opposite of the simulation in which both readings were equally informative. In a model containing both readings, reading 1 predicted hypertension more strongly than reading 2 (HR per 10 mmHg 1.13 vs 1.07, P<10⁻¹⁴), with the same direction at the imaging visit. A model with reading 1 alone also discriminated slightly better than one with reading 2 alone, although the mean of both was best. These findings argue against the common assumption that alerting inflates the first reading and makes it less informative, and they agree with office data in which discarding the first of 3 readings did not improve agreement with ambulatory BP [25,28]. Discarding the first reading, as recommended when 3 readings are taken [3], may therefore lose information; averaging all readings remains the best use of them.

Three exploratory findings do not fit a pure-noise account. First, the ICCs exceeded their permutation null, so about 5% to 10% of the variance in ΔSBP is stable within a person. Second, among participants with baseline BP below 140/90 mmHg, the BP-adjusted HR was 1.05 (1.01–1.08). Third, with |ΔSBP| from a later visit, a residual association remained after adjustment for mean BP (1.10 at the first repeat visit and 1.16 at the imaging visit). Shorter follow-up, fewer events, and a healthier imaging sample do not explain this third finding: in the same participants, with the same start of follow-up and the same events, |ΔSBP| from the baseline visit gave an HR of 1.01; truncating the baseline analysis at 3.3 years gave 1.03; and restricting it to people who later attended imaging gave 0.91. Nor is the finding specific to the imaging centers, because it was also present at the first repeat visit, which followed the baseline protocol. Age explains part of it. At baseline, the mean-BP-adjusted HR was about 1.00 below age 60 and 1.03 (1.01–1.06) at 60 or older (P for interaction=0.20), and mimicking the age and follow-up of the imaging visit within the baseline cohort gave 1.04 (1.00–1.09). Nor does hypertension arising between the visits explain it, because stricter exclusions left the estimate unchanged or larger (A8). The remaining gap lies within the wide interval of the imaging-visit estimate and may reflect chance, the larger fall between readings at that visit, or both. |ΔSBP| did not improve discrimination with any visit as baseline (ΔC ≤0.0007; all intervals included 0). None of these signals is large enough to support use of the difference in individual patients, and none has been tested outside UK Biobank.

These results have 3 implications. Two-reading differences from routine clinic or cohort protocols should not be interpreted as individual reactivity or used as a risk marker. Studies of within-visit differences or variability should report repeatability, adjust for BP from the mean of all readings or from another visit, and state which reading represents BP, because adjustment for a single reading can create or reverse an association. And the 2-reading difference carries no clinically useful prognostic information beyond BP level. Because the direction and size of the change between readings vary widely between individuals [27,29], the mean of repeated readings is far more repeatable than their difference and is the quantity that should inform risk classification.

### Strengths and limitations

The study has several strengths. A decision gate was fixed in a written protocol, and the code was validated on synthetic data, before the real data were analyzed. A published estimate was replicated before it was interpreted. BP was also taken from a different visit and corrected by regression calibration. Repeatability was estimated at 5 intervals with positive controls and a permutation null. Added value was assessed with several complementary metrics, and the results were examined across a 60-specification multiverse, 2 outcome definitions, a device-noise benchmark, and a causal diagram with a coupling simulation.

The study also has limitations. Only 2 readings were taken per visit, separated by an interview and a pulse-wave measurement rather than by silent rest. This release lacks primary-care records, so hypertension diagnosed only in primary care is missed; this lowers incidence and would bias the HR only if under-recording differed by |ΔSBP| quartile. In the strict definition, 8.9% of events were recorded only through self-report or a BP-medication report, channels that primary-care records would have captured earlier; events confined to primary care are missed entirely. Follow-up ended in 2021. Analyses that start at the imaging visit face the same incomplete ascertainment over a shorter window, so any association between |ΔSBP| and health-care contact could bias the later-visit estimates in either direction. The repeat-visit sample is healthier than the full cohort, the cohort is mostly White British, and alerting reactions may differ in ethnic groups underrepresented here, and healthy-volunteer bias applies. By design, the nocturnal-arousal hypotheses were not tested because the gate was not met. The protocol and both amendments were archived publicly only after the analyses had been run. The robustness analyses were designed after the primary result was known and written down with decision rules before they were run, so their timing rests on our own record rather than on an independent timestamp. To limit this weakness, we kept the pre-specified gate, reported the null result it produced, and chose robustness analyses that could overturn rather than support the main conclusion. The coupling simulation, the comparison of first and second readings, and the later-visit checks were added after the main results were known and are exploratory. The analyses with BP from another visit are small (2,079–2,646 events) with short follow-up; even pooled, they exclude an HR above about 1.10 but not a smaller effect, so equivalence within the primary margin was shown only with BP from the same visit. The zero-interval ICC is an extrapolation beyond the shortest observed interval (about 2 years), and the alerting-effect simulation fitted the single-reading adjustments poorly. The equivalence tests, pooling, ICC modeling, alerting-effect simulation, competing-risk models, sex-stratified estimates, calibration assessment, and stricter-exclusion checks were added after internal review and are post hoc. Finally, no external cohort was available. Replication used other visits of the same participants, with the same device and protocol, so the results need confirmation in cohorts with different devices and protocols.

## Conclusions

Within-visit BP change is mostly state variation. It does not improve prediction of hypertension beyond BP level, and its apparent effect depends on which reading represents BP. It should not be used as a risk marker, and studies of within-visit indices should guard against mathematical coupling.

## Data Availability

https://osf.io/wxpy2

https://doi.org/10.17605/OSF.IO/DCGFK

## Acknowledgments

This research was conducted using the UK Biobank Resource under application number 88159. We thank the UK Biobank participants. During preparation of this work the authors used Devin (Cognition), an artificial intelligence tool, to help draft and check analysis code. The authors reviewed and edited all output, ran all analyses themselves, and take full responsibility for the content of the publication.

## Patient and Public Involvement

Patients and the public were not involved in the design, conduct, reporting, or dissemination of this research.

## Supplemental Material

Tables S1–S13 and Figures S1–S6 (Supplemental Material). STROBE/RECORD and TRIPOD+AI checklists (separate files).

## Nonstandard Abbreviations and Acronyms

ΔSBP: within-visit change in systolic blood pressure
|ΔSBP|: absolute ΔSBP
ΔDBP: within-visit change in diastolic blood pressure
ΔPR: within-visit change in pulse rate
I0–I3: UK Biobank assessment instances 0 to 3
ICC: intraclass correlation coefficient
ICI: integrated calibration index
NRI: net reclassification improvement
AUC: area under the curve.
ΔDBP: change in diastolic BP from reading 1 to reading 2
ΔPR: change in pulse rate from reading 1 to reading 2
ΔSBP: change in systolic BP from reading 1 to reading 2
|ΔSBP|: absolute value of ΔSBP
I0–I3: UK Biobank assessment visits: baseline (I0), first repeat (I1), imaging (I2), and repeat imaging (I3)
ICC: intraclass correlation coefficient
IPAQ: International Physical Activity Questionnaire
IPCW: inverse probability of censoring weighting
NHANES: National Health and Nutrition Examination Survey
NRI: net reclassification index
PR: pulse rate

